# Gut profiles of asymptomatic *Salmonella* carriers suggest that microbiota composition may prevent disease

**DOI:** 10.64898/2026.12.10.26370143

**Authors:** Carmen Chen, Mathias Klaus-Maria Herzog, Bidong Nguyen, Michael Biggel, Youzheng Teo, Karen Barmettler, Manja Barthel, Pascale Vonaesch, Gilbert Greub, Tatiana Galperine, Roger Stephan, Wolf-Dietrich Hardt, Claire Bertelli, Benoit Guery

## Abstract

**Background:** While most persons exposed to *Salmonella* develop gastroenteritis, less than 1% of the general population is asymptomatically colonized. To identify mechanisms protecting against symptomatic infection, we characterized the gut microbiota of asymptomatic *Salmonella* carriers, symptomatic patients and healthy controls.

**Methods:** Fecal samples were collected from 9 symptomatic *Salmonella* patients, 23 asymptomatic carriers, 11 fecal microbiota transplant donors and 9 healthy individuals. Isolate virulence was assessed by genome analysis and mouse infection, and the microbiota was profiled by 16S rRNA amplicon sequencing with inferred functions.

**Results:** No genomic feature of *Salmonella* isolates was associated with symptomatic infection. Mice infected with *S.* Typhimurium or Enteritidis strains from symptomatic and asymptomatic individuals showed comparable colonization and pathology. Symptomatic and asymptomatic carriers showed similar but markedly reduced alpha diversity compared to donors and healthy individuals. Multivariate analysis distinguished all groups except donors from healthy individuals, although significantly heterogeneous group dispersions may contribute to these differences. Symptomatic profiles showed reduced prevalence of *Lachnospiraceae* and *Ruminococcaceae*, and of predicted degradation and biosynthesis functions. Community profiling identified three enterotypes resembling eubiotic-like, dysbiotic-like and intermediary profiles, with the dysbiotic profile similarly depleted in these families.

**Discussion:** The comparable virulence of symptomatic and asymptomatic isolates suggests that strain virulence does not determine whether the host develops disease. Symptomatic patients instead lacked *Lachnospiraceae* and *Ruminococcaceae*, families reported to be positively associated with gut health, while several beneficial species were enriched in non-symptomatic profiles. Future studies should investigate the protective potential of these taxa.

## Background

Salmonellosis is a diarrheal disease caused by *Salmonella* spp., a foodborne pathogen. Despite decreasing rates of non-typhoidal *Salmonella* infections (NTSi) due to increased awareness and surveillance, salmonellosis remains a major public health burden^1–4^. *S. enterica* serovar Enteritidis and Typhimurium are the two most common causes of NTSi^2^. The elderly and young remain more susceptible to *Salmonella* invasion, which may be influenced by a less stable and more dynamic microbiota composition, characterized by higher abundances of Proteobacteria or facultative anaerobes like *Escherichia coli*^5^. *Salmonella* typically colonizes the digestive tract of animals and humans through the fecal-oral route. The main reservoirs of NT *Salmonella* are poultry and livestock; most human infections occur through the consumption of contaminated food^6^. While primarily associated with raw meat, *Salmonella* outbreaks have also been reported in other products, such as chocolate^7^, pet food^8^, and peanut butter^9^.

Typical symptoms of salmonellosis include abdominal pain, diarrhea, fever, or vomiting^5^. While NTSi are frequently self-limiting and resolve spontaneously, self-care and oral hydration are important to prevent dehydration. In severe cases, antibiotics, including cephalosporins, azithromycin, and quinolones, can be used^10^.

Not all individuals colonized with NTS will develop a symptomatic infection; asymptomatic individuals are defined as symptom-free individuals yielding *Salmonella* positive stool or blood cultures. The asymptomatic colonization of the gastrointestinal tract of humans by NTS is more common in individuals with a profession associated with animals, such as individuals working in farms, abattoirs, and veterinary clinics^11,12^. In Sweden, the estimated incidence of asymptomatic *Salmonella* infection is 4.6% among adult travelers^13^. In Switzerland, the rates of asymptomatic Salmonella carriage are low, estimated to occur in less than 0.2% of individuals working in food production-related professions^14^. Cases of asymptomatic colonization usually go unreported because individuals themselves remain unaware of the infection. From a public health perspective, systematic detection is not considered essential and would be costly. However, detection of *Salmonella* in food handlers in industry is critical for public health reasons. These carriers are epidemiologically relevant as they have been found to unknowingly facilitate disease transmission and cause outbreaks^15,16^.

There are several hypotheses on why these individuals remain asymptomatic. One possible explanation is increased immunity due to frequent exposure. This is reflected, for other pathogens, in individuals working in abattoirs, where long-term workers had higher levels of antibodies for *Campylobacter jejuni*^17^ or Shiga-toxin producing *E. coli*^18^ compared to those who had worked there for a shorter period. Another possible explanation is that asymptomatic individuals are colonized by less virulent strains. Most symptomatic infections are caused by *S.* Enteritidis and Typhimurium^19^. The third explanation could be the gut microbiota protecting asymptomatic individuals from salmonellosis, as the gut microbiome may play a role in the susceptibility to NTS infection^20–25^.

The gut microbiota, or community of microorganisms inhabiting the gastrointestinal tract, comprises trillions of microorganisms, including bacteria, fungi, protozoa, and viruses. Developed after birth, its composition is influenced by various factors including type of delivery, diet, geographic location, and exposure to infections^26^. These commensal gut microbes provide beneficial effects, competing for nutrients and territory from pathogens, acting as physical barriers, breaking down indigestible fibers, and producing beneficial metabolites^20,26–29^. Alterations in microbial community composition or metabolic function result in dysbiosis, which has been linked to increased susceptibility to a variety of diseases^27^.

This study investigates *Salmonella* pathogenesis by comparing the virulence of isolates from symptomatic patients and asymptomatic carriers and identifying microbiota profiles associated with protection against *Salmonella* infection.

## Materials and Methods

### Clinical trial and sample collection

Four groups of patients were included in this study: symptomatic *Salmonella* patients, asymptomatic *Salmonella* carriers, fecal microbiota transplantation donors, and healthy individuals. All participants signed an informed consent, and this study was approved by the Ethics Committee of Vaud (CER-VD 2021-00682).

### Symptomatic *Salmonella* patients

Nine patients presenting with diarrhea at the Lausanne University Hospital (CHUV) were recruited following a *Salmonella* diagnosis by qPCR from stool or positive blood cultures between June 2021 - May 2024. Stool samples were enriched in selenite and cultured on MacConkey agar at 37°C for 18-24 hours. Fecal samples, used to diagnose their infection, were collected within 10 days of this diagnosis and stored at 4°C before processing.

### Asymptomatic *Salmonella* carriers

Employees of a large food processing company in Switzerland must subscribe to mandatory annual testing for asymptomatic carriage of *Salmonella*. Participants collected their own stool samples and sent them to the Institute for Food Safety and Hygiene, University of Zurich. Samples were enriched in parallel with selenite and Rappaport Vassiliadis enrichment broth, then plated on Brilliance *Salmonella* and XLD agar plates. Colonies displaying *Salmonella*-like phenotypes were identified as *Salmonella* by agglutination. Twenty-three individuals were identified to be asymptomatically colonized during September 2021 - Dec 2023; de-identified samples were then stored at -80°C and mailed to CHUV for DNA extraction and subsequent sequencing. Studies performed with such anonymized samples had previously been declared unobjectionable by the ethics commission of the Canton of Zurich, Switzerland (declaration req-2016-00374). Since these samples were primarily collected to ensure food safety, demographic information, including age, diet, and BMI, of the carriers was not collected.

### FMT Donor recruitment

Between June 2021 - May 2024, 11 healthy volunteers at CHUV who successfully passed stringent screening according to international recommendations were recruited as fecal microbiota transplant (FMT) donors^30–32;^ a detailed overview of the donor screening criteria is provided in **Table S1**. The fecal material was processed within six hours of production and stored at 4°C before processing. This group represents an exceptionally healthy cohort with no history of familial or somatic illnesses and will be referred to as “donors”.

### Matched control healthy individuals

Nine individuals were selected from the CoLaus study, adjusted to match the age and sex profile of the symptomatic cohort. Initiated in 2003, the CoLaus study is a population-based cohort consisting of participants from Lausanne, Switzerland, designed to investigate epidemiology and identify new genetic determinants of diseases in the Swiss population^33,34^. This group represents a more typical microbiota profile expected in a population compared to donors and will be denoted as “healthy” individuals.

### 16S rRNA metagenomic processing

A pea-sized quantity of stool suspended in 1 mL phosphate-buffered saline (PBS) was centrifuged (10 min x 500 rcf) to pellet large stool particles. The supernatant was collected and concentrated (10 min x 13,000 rcf). MagNA Pure (Roche, Switzerland) was used to extract the DNA, and the V3-V4 region of the 16S rRNA was sequenced using Illumina MiSeq platform (Illumina, USA). The reads were processed using zAMP (v0.9.20)^35^, an amplicon-based metagenomic pipeline consisting of paired-end assembly, removal of adapters and primer sequences (Cutadapt)^36^, length trimming, amplicon sequence variant (ASV) denoising (DADA2)^37^, and taxonomic assignment (EzBioCloud, 2018.05 release, pre-processed^38^). Samples that did not pass quality control due to low microbial biomass in the diagnostic sample, low-quality reads, or insufficient depth were removed.

### Whole genome analysis

Thirty *Salmonella* isolates were recovered from 32 individuals as two strains could not be cultured. Strains were sequenced using the Illumina MiSeq and MiniSeq platforms, assembled using Unicycler^39^, annotated with Prokka^40^, and classified *in silico* with SeqSero2^41^. Core genome multilocus sequence typing (cgMLST) clusters were identified using the EnteroBase *Salmonella* database^42,43^. Genome-wide association analysis (GWAS) and evaluation of annotation presence or absence were conducted using zDB^44^, a pipeline for bacterial comparative genome analysis.

### Animal experiments

Virulence was assessed in mouse infection experiments using *Salmonella* isolates randomly selected from individuals representing distinct clinical outcomes and serovars, including symptomatic Enteritidis and Typhimurium infections and asymptomatic carriage of Enteritidis, Typhimurium, and Kentucky. All animal experiments were approved by the veterinary office in Zurich and conducted under license number ZH108/22 according to Swiss national and cantonal regulations. Two independent infection experiments were performed with a total of 36 OligoMM^12^ C57BL/6^Bern^ mice, with additional details provided in **Table S2**. OligoMM^12^ B6 line originates^45^ from C57BL/6 germ-free mice that have undergone inbreeding within isolator-based colonies for over 40 generations, initially at the University of Bern and later at ETH Zurich (EPIC facility; maintained under a 12-hour light/dark cycle, 50% humidity, and a temperature of 25°C). To ensure clarity, we refer to this genotype as C57BL/6^Bern^. These mice are colonized with 12 bacterial strains representing five phyla prevalent in the murine gastrointestinal tract^45^. All experiments were conducted using male and female mice aged 8-12 weeks at the start of the experiments. The mice were provided with sterile mouse chow (3437, KLIBA NAFAG, Kaiseraugst, Switzerland) and water throughout the experiment. Each mouse was orally gavaged with approximately 5 × 10^8^ colony-forming unit (CFU) of the respective NTS strain, wild-type *S*. Typhimurium (SB300), or vehicle control (PBS). Fecal samples were collected daily and plated on MacConkey agar to quantify CFU. Additionally, Lipocalin-2 analysis was performed on the feces samples, using the DuoSet Mouse Lipocalin-2/NGAL Kit (R&D Systems), following the manufacturer’s instructions.

At the end of the experiment, mice were euthanized using carbon dioxide overdose, followed by cervical dislocation and immediate removal of vital organs. Samples from feces, cecum content, liver, spleen, and mesenteric lymph nodes were collected to determine CFU. Furthermore, cecum samples were embedded in cryo-medium, snap-frozen in liquid nitrogen, and prepared for Hematoxylin and Eosin (H&E) staining and pathological scoring.

### Statistical analysis and visualization

Statistical analysis and visualizations were generated on R (v4.2.2). Packages used include ggplot2^46^, phyloseq^47^, vegan^48^, MaAsLin2^49^, ANCOM-BC2^50^, LinDA^51^, ggpicrust2^52^, Dirichlet Multinomial^53^, tidyverse^54^, and ComplexHeatmap^55^. While independent variables such as sex, diet, age, and BMI are available for symptomatic and healthy individuals, only sex is available for asymptomatic carriers. Thus, multivariate analysis to account for additional variables could not be performed. The reads were rarefied to 64,500 reads with singletons and doubletons removed. Significant features from the GWAS were corrected using a Bonferroni adjustment with a threshold of <.05. For alpha diversity analysis, a Wilcoxon rank-sum test, used for independent and unbalanced samples, assessed the differences in Chao1, Pielou, and Shannon indices at the ASV level. Jaccard distance and Bray-Curtis dissimilarity at the species level were used for beta diversity analysis. The stress value was calculated to assess the reliability of the non-metric multi-dimensional scaling (NMDS) plots^56^, a permutational multivariate analysis of variance (PERMANOVA) to test for significance among the groups, and group-dispersion to test for homogeneity within groups. Because individuals are known to have their specific conserved signals^57^, and to focus on more dominant taxa, rare taxa with a prevalence and abundance (<10% samples), at the ASV level, were filtered, then aggregated to the species or genus level, for the differential abundance analysis. Three tools (MaAsLin2^49^, ANCOM-BC2^50^, and LinDA^51^ ) were used to identify differentially abundant species and genera, as each employs a different algorithm; taxa supported by at least two of the three were retained. Benjamini-Hochberg correction was used to adjust for the false discovery rate. The output of zAMP was used as the input for PICRUSt2 to infer the metagenomic functions of the bacterial community in our samples^58^. Differentially abundant predicted pathways were identified according to the consensus of three tools - LinDA^51^, DESeq2^59^, and limma-voom^60^. A Dirichlet multinomial mixtures (DMM) was utilized to group our samples into communities^53^. To identify the optimal number of clusters in our samples, the Akaike Information Criterion, Bayesian Information Criterion, and Laplace approximation were calculated.

## Results

### Demographic information for the study population

A total of 52 participants residing in Switzerland at the time of sample collection were recruited; demographic characteristics are presented in **Table 1**. Symptomatic patients were mostly females (66.7%) and had an average age of 47.7 ± 19.7 years. This group also presented with the highest average body mass index (BMI) at 28.4 ± 6.5 compared to the donor and healthy cohorts. For the 23 asymptomatic carriers, only the sex is known, with the majority being male (69.6%). The 11 FMT donors, including 72.7% males, have the lowest BMI at 21.8 ± 1.6 and an age of 33 ± 6.7 years. Furthermore, we selected nine healthy individuals with a similar sex and age profile to the symptomatic cohort, with a BMI of 25.2 ± 3.9.

**Table 1:** Characteristics of the study population.

|  | **Symptomatic** | **Asymptomatic** | **Donor** | **Healthy** |
|---|---|---|---|---|
| **Age** |  |  |  |  |
| n (%) | 9 (17.3%) | 23 (44.2%) | 11 (21.2%) | 9 (17.3%) |
| Mean ± SD | 47.7 ± 19.7 | - | 33 ± 6.7 | 46.8 ± 21.1 |
| **Sex** |  |  |  |  |
| Female | 6 (66.7) | 7 (30.4) | 3 (27.3) | 6 (66.7) |
| Male | 3 (33.3) | 16 (69.6) | 8 (72.7) | 3 (33.3) |
| **BMI category**<sup>1</sup> |  |  |  |  |
| Underweight | - | - | - | 1 (11.1) |
| Normal | 4 (44.4) | - | 11 (100) | 3 (33.3) |
| Overweight | 2 (22.2) | - | - | 3 (33.3) |
| Obese | 3 (33.3) | - | - | 2 (22.2) |
| Unknown | - | 23 (100) | - | - |
| Mean ± SD | 28.4 ± 6.5 | - | 21.8 ± 1.6 | 25.2 ± 3.9 |

Footnote: <sup>1</sup>BMI categories are defined according to WHO guidelines<sup>61</sup>

### Characteristics of Salmonella isolates from symptomatic patients and asymptomatic carriers

To understand the genetic diversity associated with an asymptomatic and symptomatic outcome, we performed whole genome sequencing of bacterial isolates. Of the 30 cultured isolates, eight were obtained from the symptomatic patients and 22 from the asymptomatic carriers. Asymptomatic individuals were colonized with 15 different serovars, compared to four serovar in symptomatic patients. Typhimurium and Enteritidis were the most prevalent serovars in both groups **(Fig 1A)**. In phylogenetic analyses, isolates clustered by serovars **(Fig 1B)**.

**Figure 1:**
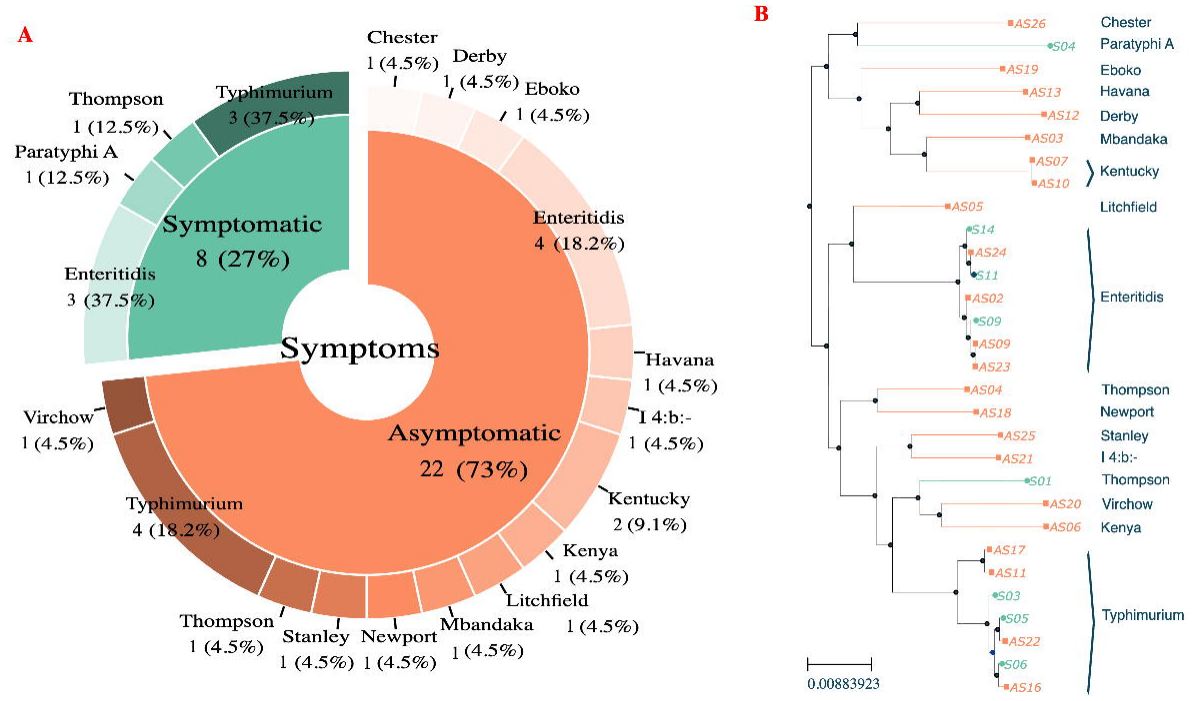
Serovar distribution and phylogenetic relationships of the culturable Salmonella isolates. **(A)** S. Typhimurium and Enteritidis were the two most prevalent serovars. **(B)** Based on the concatenated alignments of 3,232 single-copy orthologs, the isolates clustered within their respective serovars. Serovars were classified using SeqSero2, and the phylogenetic tree was generated on zDB. The colors and shapes represent the different profiles: symptomatic (green circle) and asymptomatic (orange square).

Interestingly, five of our asymptomatic isolates had identical cgMLST profiles to isolates from symptomatic infections collected during the same period in the United Kingdom, France and Ethiopia, with matching assemblies available in EnteroBase^42^. These belonged to the serovars Chester, Kentucky, Typhimurium, Virchow, and Enteritidis, with the Enteritidis strain matching five isolates from the UK **(Table S3**).

Various functional annotations were assessed using zDB. Across the 30 genomes, 2,329 COGs, 3,500 Pfam domains, 3,006 KOs, 1,073 VFs, and 56 AMR genes were identified, of which 82%, 73%, 80%, 12%, and 9%, respectively, were present in all isolates. A GWAS testing each feature for association with symptomatic infection versus asymptomatic carriage identified no significant association in the COG, Pfam, KO, AMR, or VF databases after Bonferroni correction. Based on the thirteen categories of the Virulence Factor Database, most genes belonged to the Effector delivery system or Adherence categories. At the category level, isolates from symptomatic patients carried fewer unique genes assigned to Exotoxin and Stress survival (uncorrected p = .029 and p = .041, respectively); neither comparison remained significant after correction for multiple testing, and we therefore do not interpret them further.

To confirm their phenotypic similarity in virulence, we performed a mouse infection experiment and measured pathology **(Fig 2)**. Groups of OligoMM^12^ C57BL/6^Bern^ mice were infected in two independent experiments with each *Salmonella* strain from two symptomatic patients, three asymptomatic individuals, a well-characterized virulent wild-type Typhimurium (SB300). Four PBS-treated mice served as non-infected controls. Regardless of whether the Typhimurium or Enteritidis serovars were isolated from symptomatic or asymptomatic individuals, colonization in both feces and systemic organs was similar (*p* >.05) **(Fig 2B-E)**. However, reduced colonization and pathology were observed for the Kentucky isolate originating from an asymptomatic carrier, compared to the Typhimurium and Enteritidis serovars (*p* <.05). No significant difference in virulence was found between the most prevalent serovars (Typhimurium and Enteritidis) originating from either asymptomatic or symptomatic carriers. This further supports our hypothesis of comparable virulence and the importance of colonization resistance.

**Figure 2:**
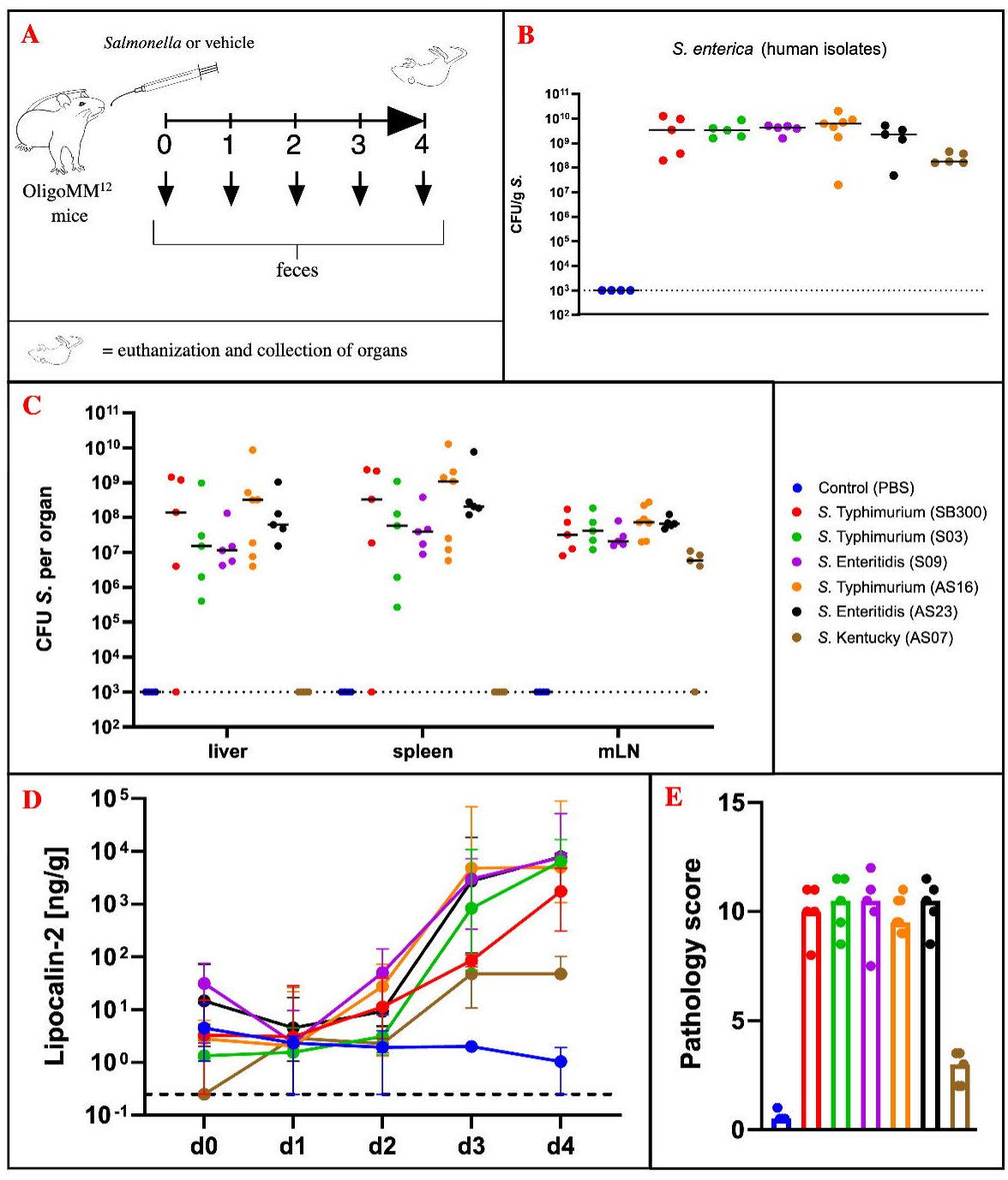
NTS densities and inflammation in OligoMM^12^ C57BL/6^Bern^ mice after infection. **(A)** Experimental design. **(B)** NTS densities (CFU/g) in the cecum content at endpoint (day 4). **(C)** NTS densities in liver, spleen, and mesenteric lymph nodes of infected mice at endpoint (day 4). **(D)** Concentration of the intestinal inflammation marker Lipocalin-2 in the feces of the mice on each day of the experiment. **(E)** Total pathology scores of the cecum tissue (H&E staining). Total pathology score is the sum of individual pathology scores for the number of goblet cells, epithelial integrity, submucosal edema, and the number of polymorphonuclear neutrophils. **(A-E)** Colors represent the Salmonella isolate or vehicle used, as well as the individual from whom it was obtained.

### Reduced microbial diversity in symptomatic and asymptomatic individuals, with each profile being distinct from one another

To understand the overall microbial diversity in the gut microbiota, we performed 16S rRNA amplicon sequencing and assessed compositional changes within and between the groups. Donors and healthy individuals exhibited significantly higher bacterial richness (Chao1) and overall diversity (Shannon) compared to both symptomatic patients and asymptomatic carriers. For evenness (Pielou), donors showed significantly higher values than both symptomatic and asymptomatic groups, whereas no significant difference was observed between healthy individuals and the other groups, suggesting potential alterations in the microbial profile associated with *Salmonella* status **(Fig 3A-C)**. While symptomatic patients may have reduced alpha diversity measures compared to their asymptomatic counterparts, this difference was not significant (*p* = .075, *p* = .39, *p* = .20, respectively), possibly also owing to the small sample size. This suggests that the diversity within the profiles was comparable regardless of whether the infection was symptomatic or asymptomatic.

**Figure 3:**
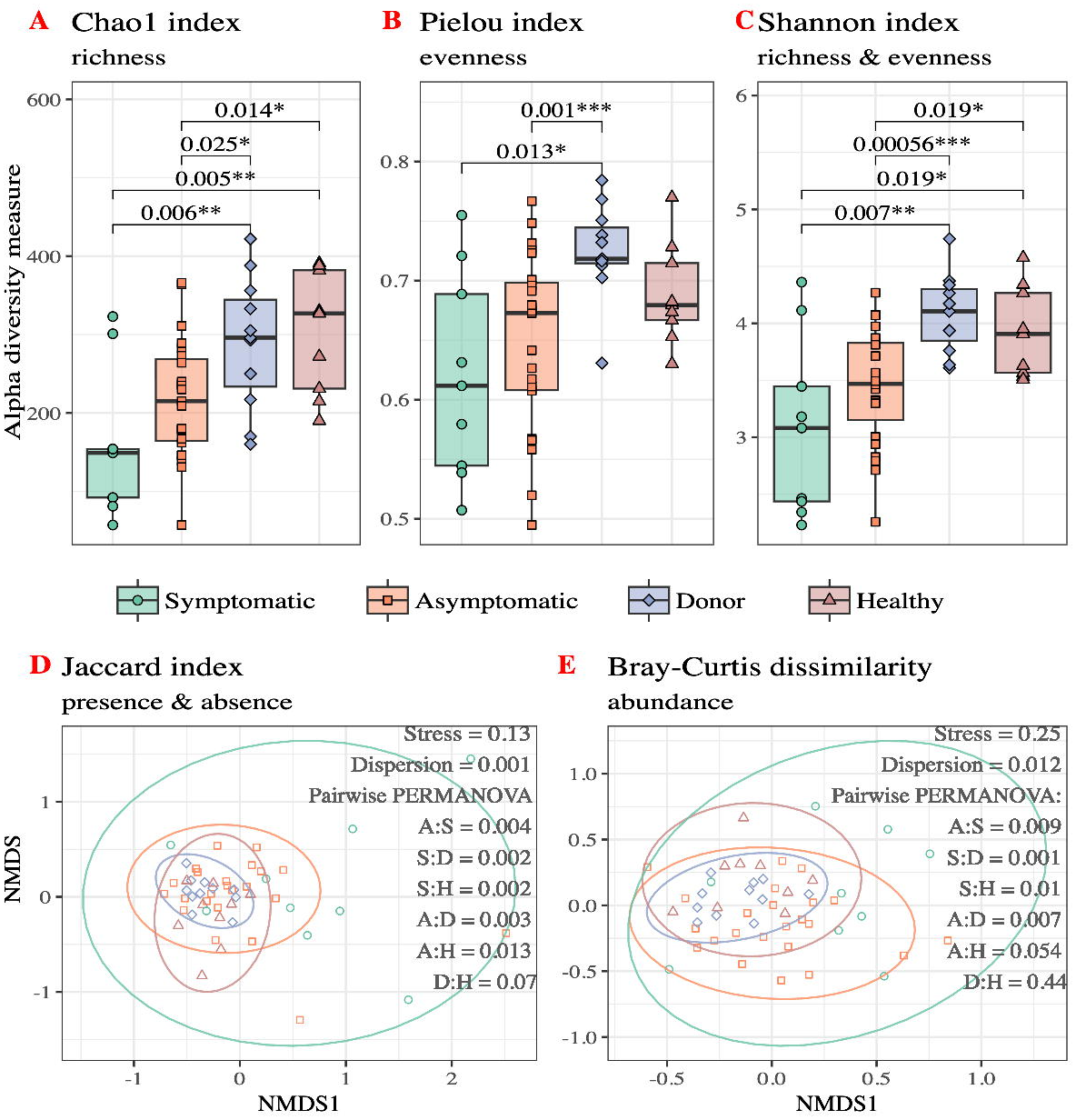
Microbial composition within and between profiles of individuals symptomatically or asymptomatically colonized with Salmonella. (A-C) The alpha diversity was assessed at the ASV level using Chao1, Pielou, and Shannon indices. Symptomatic and asymptomatic profiles have similar alpha diversity, both of which were significantly lower compared to donors and healthy individuals. (D-E) Jaccard and Bray-Curtis indices were used to assess the beta diversity between profiles at the species level. The profiles were significantly different between one another. However, a significant group dispersion may be contributing to these observed differences. (A-C) The boxplots show the median, quartiles, minimum, and maximum values. The points represent the alpha diversity measures, and the p-values were calculated using Wilcoxon Rank-Sum Test adjusted for false discovery rate using Benjamini-Hochberg. (D-E) Ellipses represent the spread of the variance of the samples within each group. The points represent the distance of each sample compared to the others.

A pairwise PERMANOVA at the species level, taking into consideration both the presence and absence (Jaccard) and abundance (Bray-Curtis) of bacteria, compared the compositions between groups. A significantly different composition between all groups **(Fig 3D-E)** except for donors compared to the healthy individuals (*p* = .079 and *p* = .44 respectively) was observed. However, a significant test of homogeneity of group dispersions (variances) indicates that heterogeneous variances may primarily contribute to the observed differences (*p* = 0.00099 for Jaccard and *p* = 0.012 for Bray–Curtis). The composition of symptomatic patients displays the largest variance, followed by asymptomatic carriers, healthy individuals, and FMT donors. Notably, the stress values of 0.13 and 0.25 for the Jaccard and Bray-Curtis distances suggest the NMDS provides a good representation for Jaccard but a poor representation for Bray-Curtis of the differences between the samples.

As indicated by the significant Jaccard distance, taxa were differentially present and absent between the groups **(Fig 3D)**. To explore which taxa contributed to these differences, shared and unique species were identified **(Fig S1)**. A total of 1,231 species were identified between all samples, of which only 25% were shared among all groups **(Fig S1A).** As individuals are known to have their own specific signals, taxa at the ASV level with both low prevalence (present in <10% of samples) and low abundance were filtered to emphasize more dominant taxa **(Fig S1B)**. Only 359 (29%) species remained, revealing that the majority of the differentially present and absent taxa were lowly abundant and prevalent. Of the 359 species, 68% of the species were present in all groups, and 18% were shared only between donors, healthy, and asymptomatic individuals. Of the latter, the majority belonged to the Clostridiales (83%) and Bacteroidiales (9%) order, or the *Lachnospiraceae* (17%), *Ruminococcaceae* (50%), and *Christensenellaceae* (9%) family.

### A protective bacterial consortium?

Other than the presence and absence, the abundance of bacteria (Bray-Curtis) between the groups was also statistically different **(Fig 3E)**. To identify which taxa were identified to be differentially enriched or reduced, profiles were compared using a combination of three bioinformatics tools, each using a different algorithm, and only those taxa identified by at least 2 out of 3 tools were selected **(Fig 4)**. When comparing the asymptomatic, donor, and healthy profiles to the symptomatic, 7, 13, and 3 genera and 4, 13, and 4 species were differentially abundant, respectively. The majority of taxa were differentially enriched in non-symptomatic profiles and belonged to the *Lachnospiraceae* or *Ruminococcaceae* family (15/23 at the genus level and 16/21 at the species level). One genus and three species were consistently differentially abundant across all profiles compared to the symptomatic: *Hominilimicola*, an unclassified *Ruminococcaceae* species, and *Roseburia faecis* showed increased abundance, whereas *Thomasclavelia ramosa* showed decreased abundance. Several other species were significantly enriched in the non-symptomatic cohorts, including the butyrate producers *Agathobacter rectalis* and *Faecalibacterium duncaniae*, the short-chain fatty acid producer *Lawsonibacter asaccharolyticus*, and the resistant starch degrader *Ruminococcus bromii*, all of which are positively associated with gut health. *Ruminococcus gnavus* was also enriched; unlike the species above, it is not a butyrate producer and is more commonly reported in association with intestinal inflammation, so the relevance of its enrichment in our non-symptomatic profiles remains unclear.

**Figure 4:**
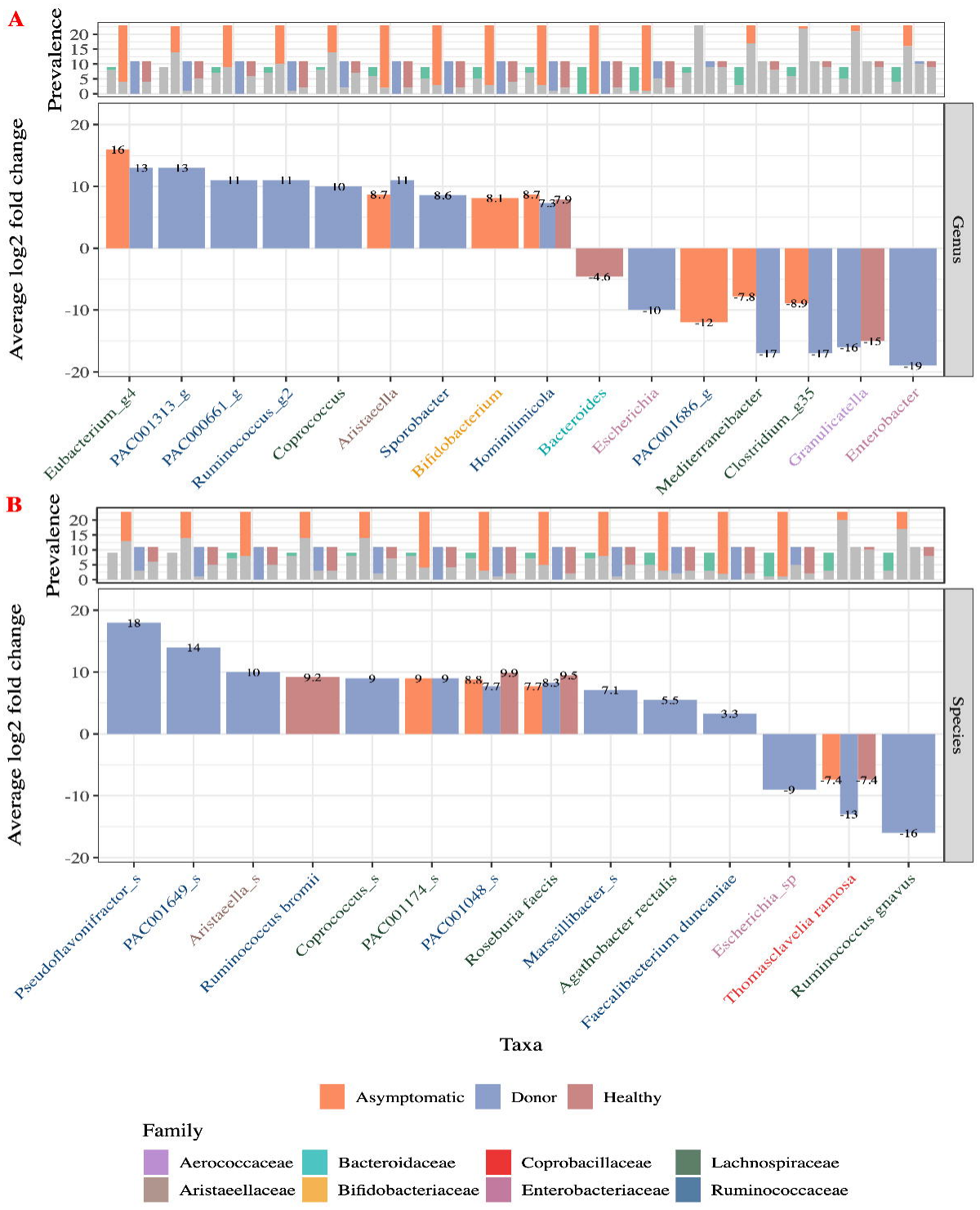
Differentially abundant taxa compared to the symptomatic profile. Differential abundance analysis using the consensus of MaAsLin2, ANCOM-BC2, and LinDA identified (A) genera and (B) species that were significantly abundant. Log_2_ fold-change values were calculated by comparing the asymptomatic (orange), donor (blue), or healthy (red) cohorts to the symptomatic (green) cohort. Most taxa identified were enriched relative to the symptomatic profile and predominantly belonged to the Lachnospiraceae or Ruminococcaceae families. Rare ASVs with a prevalence and abundance <10% were removed before aggregation to the genus or species level. The prevalence of each taxon across cohorts is shown alongside the fold-change values, with grey bars indicating absence. Bars represent the mean log_2_ fold change, while taxon colors denote their corresponding bacterial families.

In addition to the bacterial community, inferred metagenomic functions were also assessed **(Fig S2)**. Five MetaCyc pathways, involved in biosynthesis, degradation/utilization/assimilation, and the generation of precursor metabolite and energy, were identified to be differentially abundant between all profiles compared to the symptomatic cohort, according to the consensus of three tools **(Fig S2A**). Four of the five were reduced in the symptomatic patients, including pathways related to peptidoglycan biosynthesis IV (*Enterococcus faecium*) (PWY-6471), sucrose degradation IV (sucrose phosphorylase) (PWY-5384), acetylene degradation (P161-PWY), and acetyl-CoA fermentation to butanoate (PWY-5676), while the superpathway of CDP-glucose-derived O-antigen building blocks biosynthesis (PWY-5823) increased.

Compared to donors, symptomatic *Salmonella* patients saw an increase in pathways associated with biosynthesis, particularly in quinol and quinone biosynthesis. One KEGG pathway associated with the metabolism of carotenoid biosynthesis (ko00906) was enriched in all non-symptomatic profiles **(Fig S2B)**.

### Community typing identified three profiles: eubiotic-like, dysbiotic-like, and intermediary

Community typing allows for the identification of enterogroups within a large community based on the bacterial composition. Using a Dirichlet multinomial mixtures (DMM) model^53^, three clusters were identified in our cohort **(Fig 5)**. Each cluster had a distinct profile: Cluster 1 (C1) was associated with eubiosis, primarily consisting of all donors, all healthy individuals, the majority of the asymptomatic individuals, and two symptomatic patients; cluster 2 (C2) corresponded to a dysbiotic profile, mainly comprised of symptomatic individuals; and cluster 3 (C3) displayed an intermediary profile, composed of only asymptomatic carriers **(Fig 5A)**. Looking at the five most important drivers, *Ruminococcaceae* drove the profiles of C1 and C3, whereas *Bacteroides* drove C2. C3 differed from C1 by also being driven by *Escherichia* **(Fig 5B)**.

**Figure 5:**
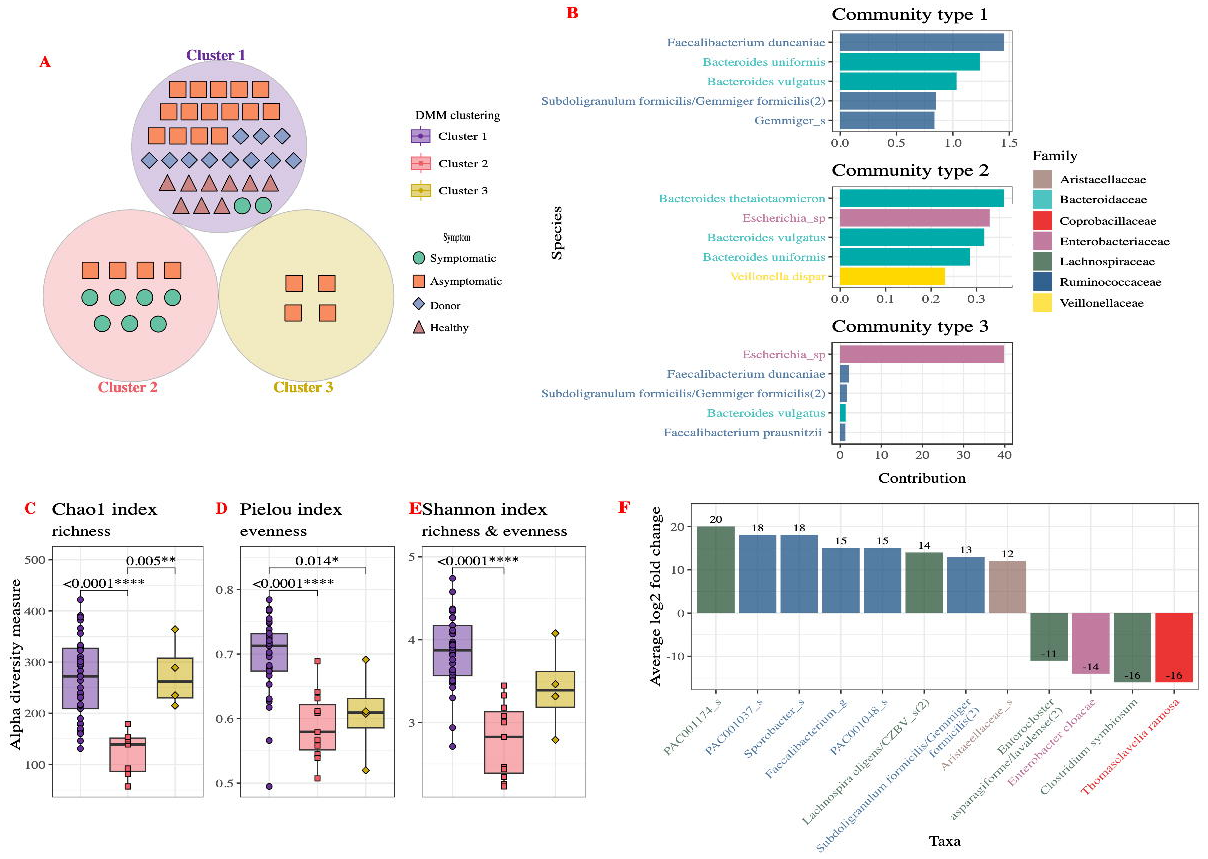
Community profiling using DMM clustering. **(A)** Dirichlet multinomial mixtures (DMM) grouped our samples into three communities; **(B)** the five most important bacterial drivers of each community are displayed. **(C-E)** Alpha diversity at the ASV level revealed significant differences between C1 and C2, which resembled a eubiotic and dysbiotic profile respectively. C3, which displayed an intermediate profile, consistently remained in-between the other clusters. **(F)** Differentially abundant taxa comparing the 15 asymptomatic samples from C1 to the reference (the 7 symptomatic samples from C2). Again, most of the taxa were differentially enriched in the eubiotic profile compared to the dysbiotic, and predominantly comprised of members from the Ruminococcaceae family. **(A)** Inner shapes and colors represent their original clinical profile and the outer circles represent which community the samples were classified into. **(B)** Colors of the bars represent the family of each taxon and their contribution to the cluster. **(C-E)** P-values were calculated using Wilcoxon Rank-Sum Test and adjusted for false discovery rate using Benjamini-Hochberg. **(F)** Rare ASVs with a prevalence and abundance <10% were removed before aggregation to the species level. Colors of the bars and the text denote their corresponding family rank.

Samples in C2 harbored significantly reduced alpha diversity indices compared to C1 (*p* <.001), while the alpha diversity in C3 consistently fell between C1 and C2 **(Fig 5C-E)**. Looking at the NMDS plot colored by DMM clusters **(Fig 5A)**, the clustering of C1 and C2 can be clearly distinguished, while C3 again falls between the two others. Based on the DMM clustering, the samples which corresponded to their symptomatic profile were compared; this comprised 15 asymptomatic samples belonging to C1 and 7 symptomatic belonging to C2 **(Fig 5F)**. Between the eubiotic-like and dysbiotic-like profiles, twelve species were identified as differentially abundant, four species were decreased in eubiotic profiles: *T. ramosa, Clostridium symbiosum, Enterobacter cloacae*, and *Enterocloster asparagiforme/lavalense* (undistinguishable based on the target sequence); the majority of increased members belong to the *Ruminococcaceae* or *Lachnospiraceae* family (7/12 species).

## Discussion

The gut microbiota is closely associated with host health and disease, and the colonization resistance it provides plays a crucial role in protecting against pathogen colonization. To understand if the bacterial community could protect against a symptomatic infection, NTS strains and gut microbiota profiles from symptomatic *Salmonella* patients, asymptomatic carriers, FMT donors, and healthy individuals were compared. A GWAS did not identify any *Salmonella* genes or functional features (COGs, Pfams, KOs, AMR, or virulence factors) to be associated with either symptomatic or asymptomatic outcomes. Mice inoculated with *Salmonella* strains isolated from both asymptomatic and symptomatic individuals demonstrated similar virulence, suggesting a potential role of the residing microbial communities for colonization resistance in protection against salmonellosis. In our symptomatic and asymptomatic cohort, Typhimurium and Enteritidis were the two most prevalent serovar, which is consistent with previous reports on the primary causes of human salmonellosis^62^. Interestingly, five asymptomatic isolates were genetically identical to strains causing symptomatic infections in other countries, as reported in EnteroBase, further supporting the hypothesis that strain virulence alone does not determine clinical outcome. Jertborn et al.^13^ reported that the majority of close contacts of individuals symptomatically infected with *Salmonella* exhibited asymptomatic carriage despite colonization with the same strain, a pattern also reported for other enteric pathogens such as *Campylobacter spp.*^63,64^. In a similar study, Dicksved et al.^63^ compared the profiles of abattoir workers who were symptomatically and asymptomatically infected with *Campylobacter*. Consistent with our findings, they report an increase of *Escherichia* and a reduction of a *Lachnospiraceae* sp. in their symptomatic cohort. Another study also reported an enrichment in *Lachnospiraceae* and *Coprococcus* in travelers who did not become infected with *Campylobacter*, in agreement with our findings^64^. These patterns suggest a potentially similar mechanism of protection by the microbiota in bacterial GI diseases. However, the limited sample size may have impacted the statistical power of the analysis. A power analysis for a one-way ANOVA across four groups (α = 0.05, power = 0.80, medium effect size f = 0.25) indicated that 45 participants per group would be required to detect differences among the groups.

When comparing the composition within and between groups, distinctive profiles were observed. While symptomatic and asymptomatic *Salmonella* profiles exhibited reduced alpha diversities compared to donors and healthy controls, they were comparable to one another. While beta diversity analysis suggested most profiles were distinct, significant group dispersion may account for this observation. Other studies have also reported an overall reduction in bacterial diversity after *Salmonella* infection, with an increase of potentially pathogenic bacteria such as *Enterobacteriaceae*^65^ and loss of beneficial bacteria such as *Bifidobacterium, Lactobacillus, Ruminococcus* and other short-chain fatty acid (SCFA) producing bacteria^5,65–67^. An inverse correlation between *Enterobacteriaceae* and *Lachnospiraceae* was reported in *Salmonella* colonization^65^.

The majority of bacterial families absent in symptomatic patients are positively associated with gut health. For example, members of the *Lachnospiraceae* and *Ruminococcaceae* families contribute to the fermentation of dietary fibers, producing SCFAs such as acetate, propionate, and butyrate. These SCFAs play various roles in maintaining intestinal homeostasis, including modulating cholesterol, reducing obesity, dampening inflammatory responses, and producing antimicrobial and immunomodulatory compounds^68,69^. Similarly, *Hominilimicola*, the only genus consistently enriched in non-symptomatic profiles, may act as a keystone species initiating fermentation of xanthan gum, generating oligosaccharides that can be further metabolized by secondary degraders such as *Bacteroides* and *Parabacteroides*^70,71^. Several other species depleted in the symptomatic profile, including *A. rectalis* (formerly *Eubacterium rectale*), *R. faecis*, *R. bromii*, and *F. duncaniae*, are well-established contributors to gut function. *A. rectalis* is a major butyrate producer^72^; butyrate is the preferred energy source for colonocytes and possesses anti-inflammatory properties^73–75^. Its abundance correlates with reduced frailty, improved cognition, and increased SCFA production^76^, and it preferentially colonizes the mucus layer, potentially increasing butyrate bioavailability at the epithelium^77^. Similarly, *R. faecis* produces bacteriocin-like substances, and other *Roseburia* species generate SCFAs^78^, while *R. bromii* acts as a resistant starch degrader, converting resistant starch into SCFAs^79,80^. *F. duncaniae* (formerly *F. prausnitzii*) is a butyrate-producing commensal capable of alleviating colitis in mice^81,82^ and is reduced in patients with IBD^83^ and metabolic disease^84^. The enrichment of *R. gnavus* in non-symptomatic profiles was unexpected, as this species has been associated with inflammatory bowel disease and produces an inflammatory glucorhamnan polysaccharide^85,86^. Whether this reflects a protective contribution, strain-level variation within the species, or the limits of species-level resolution from V3-V4 amplicon data cannot be resolved by our dataset.

Furthermore, *A. rectalis* and *R. faecis* depletion has been reported in Typhimurium-infected mice and piglets^87–89^, or other gastrointestinal diseases such as inflammatory bowel disease (IBD), ulcerative colitis, and Crohn’s disease^90–93^.

Notably, *T. ramosa* was absent from the healthy cohort yet detected in 67% of symptomatic patients. *T. ramosa* (formerly *Clostridium ramosum*) promotes diet-induced obesity in gnotobiotic mice, and the symptomatic group had the highest mean BMI of our cohorts (28.4, versus 25.2 in healthy individuals and 21.8 in donors)^94^. As BMI was unavailable for the asymptomatic carriers, we could not test this association, and the higher BMI of the symptomatic group may equally reflect its older mean age or the small size of each cohort. The loss of these beneficial species in symptomatic individuals may contribute to susceptibility to symptomatic infection^95^.

A major limitation of 16S rRNA amplicon sequencing is that it cannot directly infer gene content or functional capacity^96^. To address this, PICRUSt2, one of the most reliable tools for inferring functional profiles from 16S rRNA data, was used^96^, revealing that the symptomatic profile had reduced abundances of pathways such as PWY-5676 and PWY-5384. PWY-5676 is involved in converting acetyl-CoA to butyrate, a key SCFA for intestinal homeostasis^97^, anti-inflammatory signaling, and mucosal immunity, whereas PWY-5384 represents a sucrose degradation pathway commonly associated with *Bifidobacterium* species^98,99^. Depletion of butyrate-producing bacteria has been associated with expansion of *Enterobacteriaceae*, which can trigger metabolic and inflammatory perturbations that disrupt epithelial barrier function^100,101^. *Bifidobacterium* also exhibits antagonistic activity against *Salmonella*^102,103^, produces inhibitory substances, stimulates host immunity, and competes with pathogens^104^. Consistently, *Bifidobacterium* abundance was significantly reduced in symptomatic patients compared to asymptomatic individuals.

Additionally, the KEGG carotenoid biosynthesis pathway (ko00906) was enriched in all non-symptomatic profiles. Carotenoids are fat-soluble pigments that cannot be synthesized by humans *de novo* and must be introduced through the diet. They can modulate the gut microbiota by increasing beneficial taxa such as *Lachnospiraceae*, *Bifidobacterium*, and *Roseburia*, enhancing SCFA production, and alleviating inflammation in preclinical models^105–107^. Supplementation with carotenoid-rich products may further protect the intestinal epithelium and prevent inflammation or colorectal cancer^108,109^. Altogether, the reduced abundance of these functional pathways in symptomatic patients highlights a loss of butyrate-producing, sucrose-phosphorylating, and carotenoid-synthesizing bacteria, potentially contributing to the distinct clinical phenotype.

Community typing clustered our cohorts into three communities, representing a eubiotic (C1), dysbiotic (C2), and intermediary-like (C3) profile. Unsurprisingly, the positively associated gut health bacteria *Ruminococcaceae* was an important driver for C1. *Bacteroides*, on the other hand, was most important for C2; while generally considered beneficial, these bacteria may behave as opportunistic pathogens^110^. In concurrence, Kempf et al.^111^ also observed enrichment of *Bacteroides* in high-shedding pigs infected with *Salmonella*, suggesting this enrichment may be attributed to the fermentation of aromatic amino acids by *Bacteroides*. Three differentially enriched species between C1 and C2 were also significant between symptomatic patients, asymptomatic carriers, donors, and healthy individuals: one *Ruminococcaceae* and two *Lachnospiraceae* species. *Enterobacter cloacae* was identified to be reduced in C1; however, it should be noted that EzBioCloud misclassifies *Salmonella* as *E. cloacae* due to high read similarity in the V3-V4 regions of the 16S rRNA gene. This represents a recognized limitation of species-level identification of *Salmonella* using 16S amplicon metagenomics to profile the microbiota^112^. This misclassification was confirmed *in silico*; despite this limitation, EzBioCloud remained the database of choice due to its higher accuracy in classifying *Enterobacteriaceae* at the genus and species level, along with its lower false-positive and false-negative rates^113,114^.

## Conclusion

To investigate the mechanisms that protect against a symptomatic infection, the microbiota profiles of individuals symptomatically and asymptomatically infected with *Salmonella*, as well as FMT donors and healthy individuals, were evaluated. A GWAS on genomic variations among the *Salmonella* isolates did not identify any significant genes or features associated with specific clinical outcomes. Therefore, other factors, such as microbiota composition, host immunity, or diet, may determine whether NTS exposure leads to enteric disease. This was corroborated by a mouse infection experiment, which demonstrated that symptomatic and asymptomatic isolates exhibited similar levels of virulence. Metagenomic profiling revealed that symptomatic and asymptomatic individuals have comparable alpha diversity, which was statistically reduced compared to donors and healthy individuals. Notably, the symptomatic profile exhibited a loss of *Ruminococcaceae* and *Lachnospiraceae*, bacterial families often associated with gut health. Predictive functional analysis further suggests symptomatic profiles were characterized by a reduction in butyrate-producing, sucrose-phosphorylating, and carotenoid-synthesizing bacteria. Several species positively associated with gut health were significantly reduced in patients. In addition to functional profiling, future experiments should focus on functionally assessing the putative protective effects of the identified phylotypes.

## Data Availability

Raw metagenomic data is available from the European Nucleotide Archive in bioprojects PRJEB131864 for FMT donors and PRJEB131863 for symptomatic and asymptomatic carriers. Genome assemblies for the Salmonella enterica strains are found in bioprojects PRJNA1132578 and PRJEB131863 for strains from asymptomatic and symptomatic carriers respectively. All other data supporting the findings of this study are available from the corresponding author on reasonable request.

## Acknowledgments

The authors would like to thank Johner Niklaus for the technical help on data recovery and publication. We also thank Sylvie Umwali, Dan Becker, Valérie Sormani, and Keyvan Moser, Rizlène Dira, Anne-Laure Chanson, Olga Martin, the sequencing platform of the DMLP and the CHUV Transplantation de Microbiote Fécal team for their assistance in recruiting participants, collecting information, and processing the samples.

## Funding

This work was supported as a part of NCCR Microbiomes, a National Centre of Competence in Research, funded by the Swiss National Science Foundation (grant numbers 180575 and 225148). This project has received funding from the European Union’s Horizon 2020 research and innovation program under the Marie Sklodowska-Curie grant (agreement number 956279) to Wolf-Dietrich Hardt.

## CRediT authorship contribution statement

Conceptualization CC, BG, WDH, CB. Data curation CC, BN, MBi, YT, MBa. Formal analysis CC, YT, KB, MBi. Funding acquisition BG, WDH, CB. Methodology CC, MH, RS, TG. Project administration BG, CB. Supervision CB, BG, WDH, RS. Validation PV, GG. Visualization CC. Writing – original draft CC, MH, BN. Writing – review and editing all co-authors.

## Declaration of competing interest

The authors declare that they have no known competing financial interests or personal relationships that could have appeared to influence the work reported in this paper.

## Declaration of generative AI and AI-assisted technologies in the manuscript preparation process

During the preparation of this work the authors used Claude Code (Anthropic) to assist with language editing and revision. After using this tool, the authors reviewed and edited the content as needed and take full responsibility for the content of the published article.

---

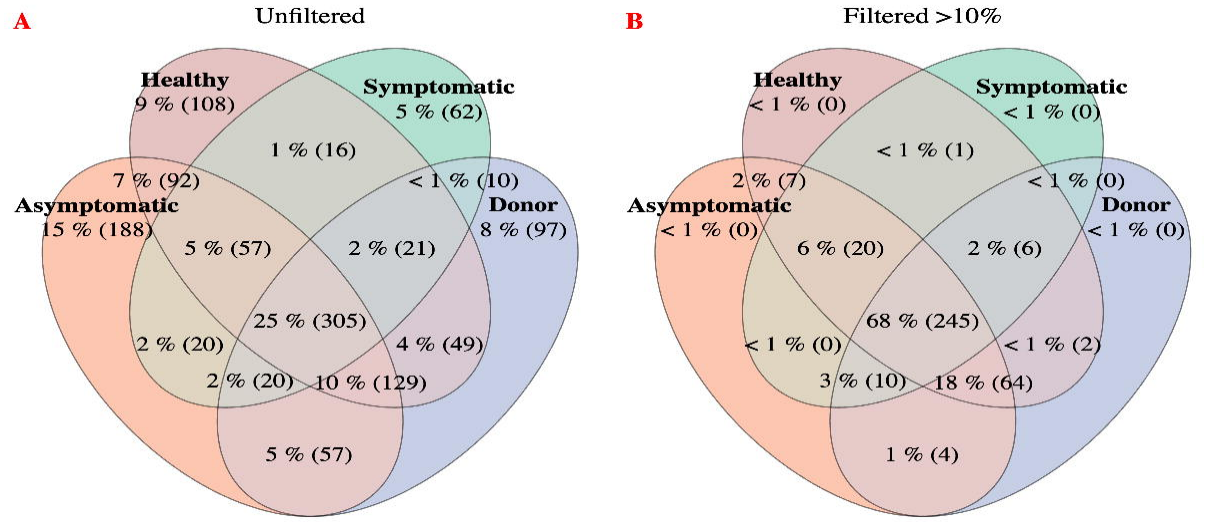

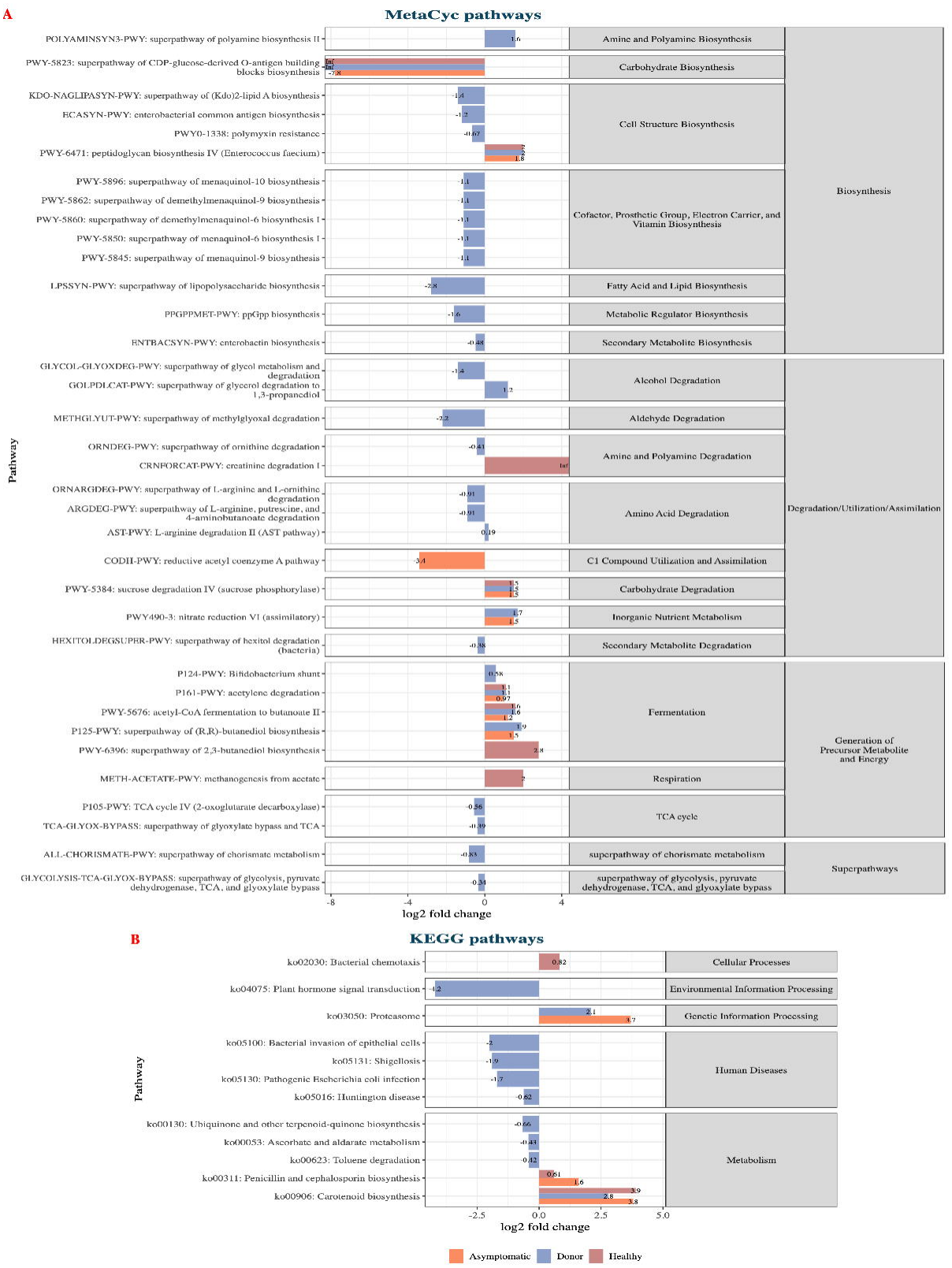

## Notes

### Competing Interest Statement

The authors have declared no competing interest.

### Author Declarations

All participants signed an informed consent, and this study was approved by the Ethics Committee of Vaud (CER-VD 2021-00682). All animal experiments were approved by the veterinary office in Zurich and conducted under license number ZH108/22 according to Swiss national and cantonal regulations.

