## Supplemental material for "Gut profiles of asymptomatic *Salmonella* carriers suggest that microbiota composition may prevent disease"

**Supplementary Information**

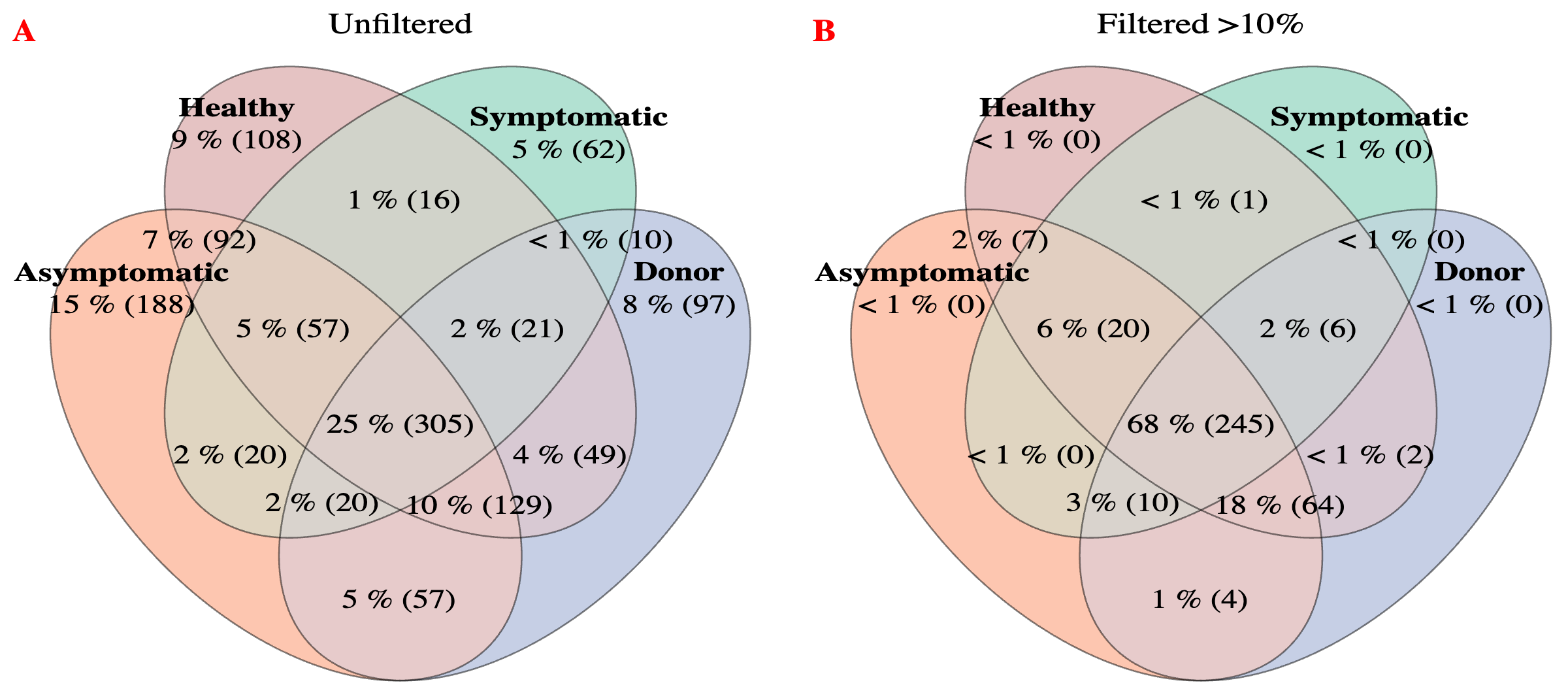

**Figure S1: Species conservation across profiles.** Species shared and uniquely present among the profiles were identified **(A)** before and **(B)** after removing rare ASVs. Prior to filtering, only 25% of species were shared across profiles, however, this increased to 68% after excluding lowly prevalent and abundant ASVs (<10%), indicating that many uniquely shared species are uncommon and lowly abundant. Notably, most species absent in symptomatic profiles, belong to the families Lachnospiraceae, Ruminococcaceae, and Christensenellaceae, all of which are positively associated with health.

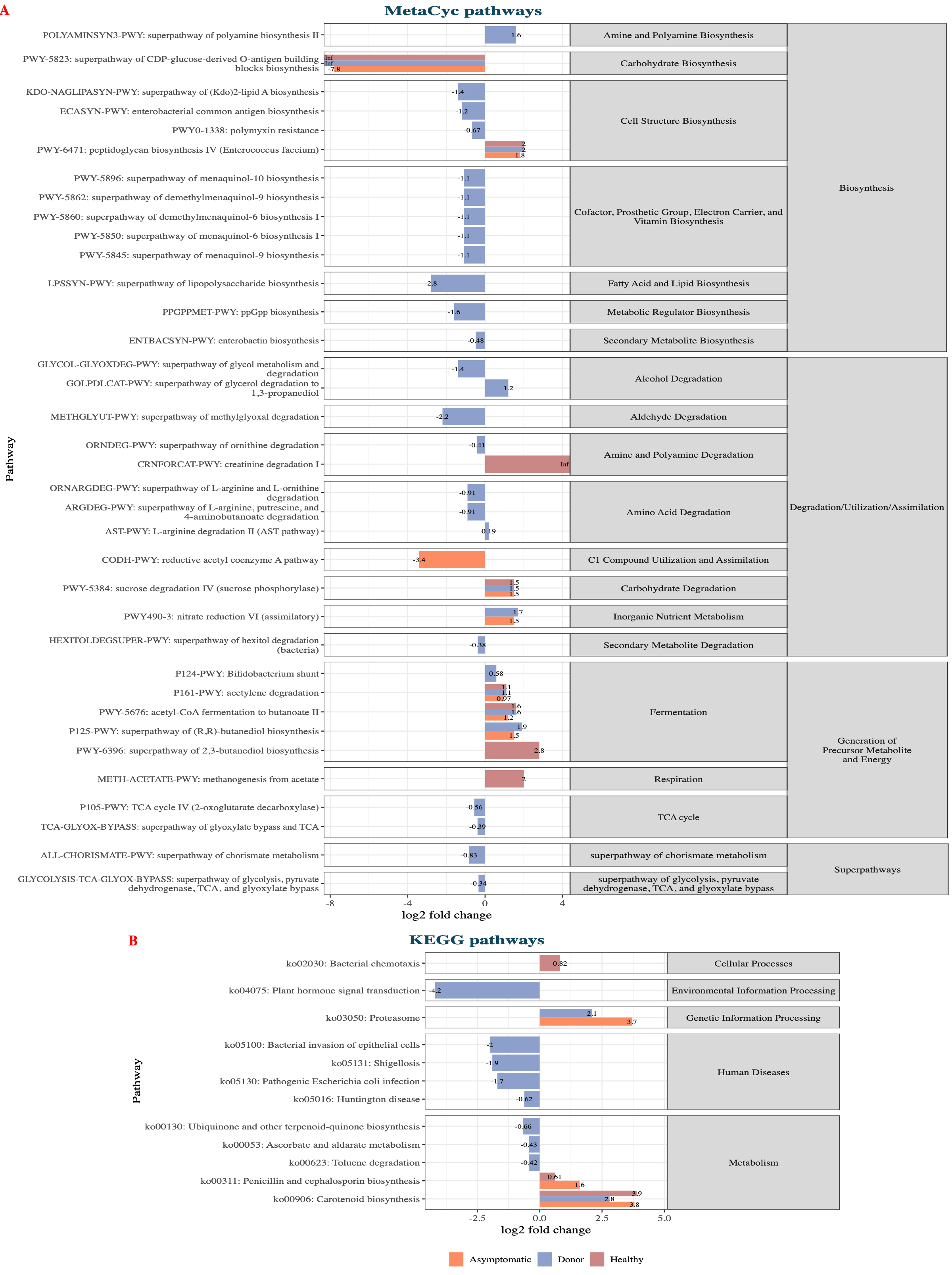

**Figure S2: Inferred MetaCyc and KEGG pathways from 16S data.** To infer the functional profile, metagenomic functions were predicted using PICRUSt2. Differential abundance analysis using the combination of DESeq2, LinDA, and limma-voom identified pathways that are significantly abundant. **(A)** MetaCyc pathways are categorized by their root class (right-most), and sub-class (left facet). **(B)** KEGG pathways are also split by classes. **(A-B)** Bars represent the log-2-fold change value which was calculated using the R package ggpicrust2, with the color of the bars indicating the group which is being compared to the reference (symptomatic).

**Table S1**: Biological screening of donors for fecal microbiota transplantation for the indication of *Clostridioides difficile*.

| **Analysis** | **Group** | **Test** |
| --- | --- | --- |
| **Blood Analysis** | Hematology | Full blood count |
|  | Chemistry | Creatinine |
|  |  | C reactive protein |
|  |  | Albumin |
|  |  | Liver enzymes and liver function tests |
|  |  | Glycated hemoglobin |
|  | Viruses | Hepatitis A (IgM anti-HAV) |
|  |  | Hepatitis B (HBsAg, total anti-HBc, anti-HBs) |
|  |  | Hepatitis C antibody |
|  |  | Hepatitis E (IgM, IgG) |
|  |  | HIV (anti-HIV 1/2, p24 antigen) |
|  |  | HTLV-1/2 (anti-HTLV-1/2) |
|  | Bacteria | *Treponema pallidum* antibodies (TPHA) |
|  | Parasites | *Strongyloides stercoralis* (serology) (only if travel to a risk area) |
|  |  | *Entamoeba histolytica* (serology) |
| **Stool Analysis** | Bacteria | *Clostridioides difficile* |
|  |  | *Campylobacter jejuni/coli* |
|  |  | *Salmonella spp* |
|  |  | *Shigella spp* |
|  |  | Entero-invasive *E. coli* |
|  |  | Shiga toxins STx1 and STx2 |
|  |  | *Yersinia enterocolitica* |
|  |  | *Helicobacter pylori* |
|  | Viruses | Adenovirus |
|  |  | Rotavirus |
|  |  | Norovirus groups I and II |
|  |  | Hepatitis E |
|  |  | SARS-CoV-2 |
|  | Parasites | *Giardia intestinalis* |
|  |  | *Cryptosporidium hominis/parvum* |
|  |  | *Entamoeba histolytica* |
|  |  | Helminths |
|  |  | *Dientamoeba fragilis* |
|  |  | *Strongyloides stercoralis* |
|  |  | *Blastocystis hominis* |
|  | Multi-resistant bacteria | Carbapenemase-producing Enterobacterales |
|  |  | Extended-spectrum beta-lactamases |
|  |  | Vancomycin-resistant Enterococci |
|  |  | Methicillin-resistant *Staphylococcus aureus* |
|  | Immunological marker | Calprotectin |
| **For severely immunosuppressed patients** | Blood | Cytomegalovirus (CMV) IgM and IgG |
|  |  | Epstein-Barr virus (EBV) IgM and IgG |
|  |  | Toxoplasmosis (IgG, IgM) |
|  | Stool | *Plesiomonas shigelloides* |
|  |  | Adenovirus |
|  |  | Parechovirus |
|  |  | Astrovirus |
|  |  | Enterovirus |
|  |  | Sapovirus |
|  |  | *Cyclospora* |
|  |  | *Isospora* |
|  |  | *Microsporidia* |

**Table S2**: Distribution of mice in the virulence infection experiment. Summary of the mice used per *Salmonella* strain (or control) in the virulence infection experiment, including serovar, number of mice, and cage allocation across two independent experiments using OligoMM^12^ C57BL/6^Bern^ mice.

| **Individual** | **Serovar** | **Infection status** | **Experiment 1** | | **Experiment 2** | |
| --- | --- | --- | --- | --- | --- | --- |
|  |  |  | **Cage** | **Mice** | **Cage** | **Mice** |
| PBS | PBS | Negative control | 1 | 2 | 1 | 2 |
| SB300 | Typhimurium | Positive control | 1 | 2 | 1 | 3 |
| S03 | Typhimurium | Symptomatic | 1 | 3 | 1 | 2 |
| S09 | Enteritidis | Symptomatic | 1 | 2 | 1 | 3 |
| AS16 | Typhimurium | Asymptomatic | 1 | 3^*^ | 2 | 4 |
| AS23 | Enteritidis | Asymptomatic | 1 | 2 | 1 | 3 |
| AS07 | Kentucky | Asymptomatic | 1 | 2 | 1 | 3 |

*Note:*^*^One mouse was euthanized on day 3 due to rapid disease progression.

**Table S3**: CgMLST clusters of asymptomatic isolates identified in other countries outside Switzerland using EnteroBase. EnteroBase report and associated metadata for the five asymptomatic isolates that were genetically identical to strains identified in other countries, including information on collection year, country, serovar, cgMLST hierarchical clustering (HC0 indicating indistinguishable profiles), and symptomatic infection status. Isolates included in our analysis are indicated by an asterisk. Symptomatic infection status of the French and British isolates was confirmed by personal communication with public health authorities.

| **Cluster** | **Uberstrain** | **Name** | **Source Niche** | **Collection Year** | **Country** | **Serovar** | **HC0** | **Sample ID** | **Symptomatic status** |
| --- | --- | --- | --- | --- | --- | --- | --- | --- | --- |
| Cluster_A | SAL_VB7164AA | 202311757 | Human | 2023 | France | Kentucky | 386470 |  | Symptomatic |
| Cluster_A* | SAL_CC4796AA | *S. enterica* N22-2793 | Human | 2022 | Switzerland | Kentucky | 386470 | SAMN42350235 | Asymptomatic |
| Cluster_B | SAL_BC1343AA | 1168006 | Human | 2023 | UK | Chester | 320289 | SAMN41987126 | Symptomatic |
| Cluster_B* | SAL_CC4797AA | *S. enterica* N23-3271 | Human | 2023 | Switzerland | Chester | 320289 | SAMN42350254 | Asymptomatic |
| Cluster_C | SAL_YB6867AA | 1485342 | Human | 2024 | UK | Enteritidis | 412141 | SAMN41155126 | Symptomatic |
| Cluster_C | SAL_YB7166AA | 1484025 | Human | 2024 | UK | Enteritidis | 412141 | SAMN41178554 | Symptomatic |
| Cluster_C | SAL_YB7178AA | 1485861 | Human | 2024 | UK | Enteritidis | 412141 | SAMN41178577 | Symptomatic |
| Cluster_C | SAL_ZB1077AA | 1492918 | Human | 2024 | UK | Enteritidis | 412141 | SAMN41343851 | Symptomatic |
| Cluster_C | SAL_ZB1221AA | 1492917 | Human | 2024 | UK | Enteritidis | 412141 | SAMN41315658 | Symptomatic |
| Cluster_C* | SAL_CC4799AA | *S. enterica* N23-3106 | Human | 2023 | Switzerland | Enteritidis | 412141 | SAMN42350252 | Asymptomatic |
| Cluster_D | SAL_XB6056AA | 1844897 | Human | 2023 | UK | Virchow | 359312 | SAMN40354911 | Symptomatic |
| Cluster_D | SAL_XB6900AA | 1831240 | Human | 2023 | UK | Virchow | 359312 | SAMN40406988 | Symptomatic |
| Cluster_D* | SAL_CC4803AA | *S. enterica* N23-2837 | Human | 2023 | Switzerland | Virchow | 359312 | SAMN42350248 | Asymptomatic |
| Cluster_E | SAL_EA8239AA | CFSAN031780 | Human | 2013 | Ethiopia | Typhimurium | 6647 | SAMN03577313 | Unknown |
| Cluster_E | SAL_ZB6327AA | 1373013 | Human | 2024 | UK | Typhimurium | 6647 | SAMN41482937 | Symptomatic |
| Cluster_E* | SAL_CC4809AA | *S. enterica* N23-2346 | Human | 2023 | Switzerland | Typhimurium | 6647 | SAMN42350243 | Asymptomatic |
